# Large language model generated meal plans for hypertension nutrition therapy: A feasibility study

**DOI:** 10.64898/2026.12.30.26371726

**Authors:** Vijaya Parameswaran, Neil Deo, Mahathi Chitti, Hersha Iyer, Behnam Rahdari, Andrea M Krenek, Yue Hu, Shriti Raj, Rajesh Dash, Christopher Gardner, David J Maron

**Author notes:** Corresponding author: Dr. Vijaya Parameswaran, Stanford Prevention Research Center, Stanford, CA.

## Abstract

**Background:** The Dietary Approaches to Stop Hypertension (DASH) eating pattern lowers blood pressure. It is uncertain whether DASH meal plans can be translated and scaled using artificial intelligence.

**Objective:** To conduct a feasibility study comparing DASH meal plans generated by six large language models (LLMs) and a registered dietitian (RD) for accuracy, acceptability, and harm potential.

**Methods:** Two distinct cases, each with DASH and nutrient targets, were used to generate seven-day meal plans from seven generators: Gemini 3.8 Flash (Gm3.8), DeepSeek-R1 (DS), two newer models (Claude 5 Opus [C5] and GPT-5.6 [G5.6]) and their corresponding older versions (Claude 3.6 Sonnet [C3.6] and GPT-4o [G4o]), and an RD. We assessed accuracy: DASH (0–9) and nutrition-prescription concordance (0–6), and harm potential. C3.6, G4o, DS and RD were assessed for recipe acceptability by six lay reviewers. Mixed-effects models assessed acceptability.

**Results:** The dataset included 392 meals, 461 recipes, and 2,904 ingredient entries. RD plans had the highest DASH scores and met all six nutrient targets in both cases; no LLM did. LLM performance differed by case and concordance measure. Among LLMs, C5 achieved the highest DASH concordance in Case 1 (7/9) and nutrition-prescription concordance in Case 2 (5/6). Only RD and C5 triggered no harm indicators. RD recipes received the highest acceptability ratings.

**Conclusion:** Newer LLMs outperformed their predecessors and approached RD performance on some measures, but the RD outperformed LLMs overall. Our comprehensive evaluation framework across two distinct cases revealed performance limitations, indicating the need for clinician oversight of current LLM-generated therapeutic meal plans.

## INTRODUCTION

Hypertension affects approximately 1.3 billion adults worldwide. It is the leading modifiable risk factor for cardiovascular morbidity and mortality (1,2), making its prevention and management a global cardiovascular health priority. The Dietary Approaches to Stop Hypertension (DASH) feeding trials demonstrated that a dietary pattern rich in fruits, vegetables, whole grains, and low-fat dairy, and reduced in saturated fat and sodium, significantly lowered blood pressure in adults with and without hypertension (5). Despite this evidence, the DASH diet remains underused in contemporary hypertension management (8,9), and patient adherence is limited (10,12).

Translating DASH recommendations into therapeutic meal plans requires meeting recommended food-group servings and prescribed nutrient requirements while accommodating individual energy needs, cultural food preferences, and dietary restrictions. Such meal planning is an important component of dietary self-management, helping translate nutrition prescriptions into daily food choices. Adapting DASH recommendations to culturally diverse dietary patterns requires consideration of both appropriate food substitutions and their nutritional composition (36).

Large language models (LLMs), a class of generative artificial intelligence (AI), are increasingly applied in healthcare (13) in both clinical and public-facing applications. LLMs offer an opportunity to produce accessible and scalable DASH-aligned nutrition support. However, prior studies show that LLM-generated nutrition and meal-planning guidance can overlook disease-specific constraints, misestimate nutrient content, and include potentially unsafe recommendations (14–20). These findings have direct implications for hypertension management as LLMs are already being used by the general public for health and nutrition information (13), often without clinician oversight. At the same time, newer LLM versions have shown rapid performance gains across a range of benchmarked tasks, raising the possibility that findings from earlier models may not reflect the capabilities of newer versions (21). Accordingly, DASH meal plans generated by newer models, along with their predecessors, must be evaluated for clinical appropriateness and safety using comprehensive holistic language model frameworks for nutrition tasks.

In this feasibility study, we compared seven-day DASH meal plans generated by a registered dietitian and six LLMs (older and newer versions from two model families and two additional models) across two distinct cases differing in calorie requirements, dietary restrictions, and cultural food preferences. Meal plans were evaluated for accuracy, acceptability, and harm potential.

## METHODS

### Study Design and Meal Plan Generation

Two synthetic patient cases with distinct nutrition prescriptions and adapted DASH targets were evaluated: Case 1, American omnivore (1,600 kcal/day), and Case 2, Indian vegetarian (2,000 kcal/day) (Supplement S1). Each case was provided to a registered dietitian (RD) and six large language models (LLMs): GPT-4o (G4o) and GPT-5.6 Sol–high thinking (G5.6) (OpenAI); Claude 3.6 Sonnet (C3.6) and Claude 5 Opus–high thinking (C5) (Anthropic); DeepSeek-R1 (DS) (DeepSeek-AI); and Gemini 3.8 Flash–high thinking (Gm3.8) (Google). LLMs were accessed through Stanford Medicine’s secure platform between April 17 and May 8, 2025, and August 1 and September 1, 2026. An RD experienced in preventive cardiology was selected by convenience sampling as the human comparator and did not have access to the LLM-generated plans. All generators were assigned the same seven-day meal-planning task. The task prompts and instructions are provided in Supplement S2.

### Evaluation Framework

We adapted the Holistic Evaluation of Language Models for Medical Tasks (MedHELM) framework (22) to evaluate LLM-generated therapeutic meal plans. The resulting Holistic Evaluation of Language Models for Nutrition Tasks (NUTRIHELM) framework assessed three domains: accuracy, acceptability and harm potential (Figure 1). Accuracy was assessed using deterministic measures of DASH and nutrition prescription concordance; acceptability was assessed through structured human review; and harm potential was assessed using prespecified clinical thresholds.

**Figure 1:**
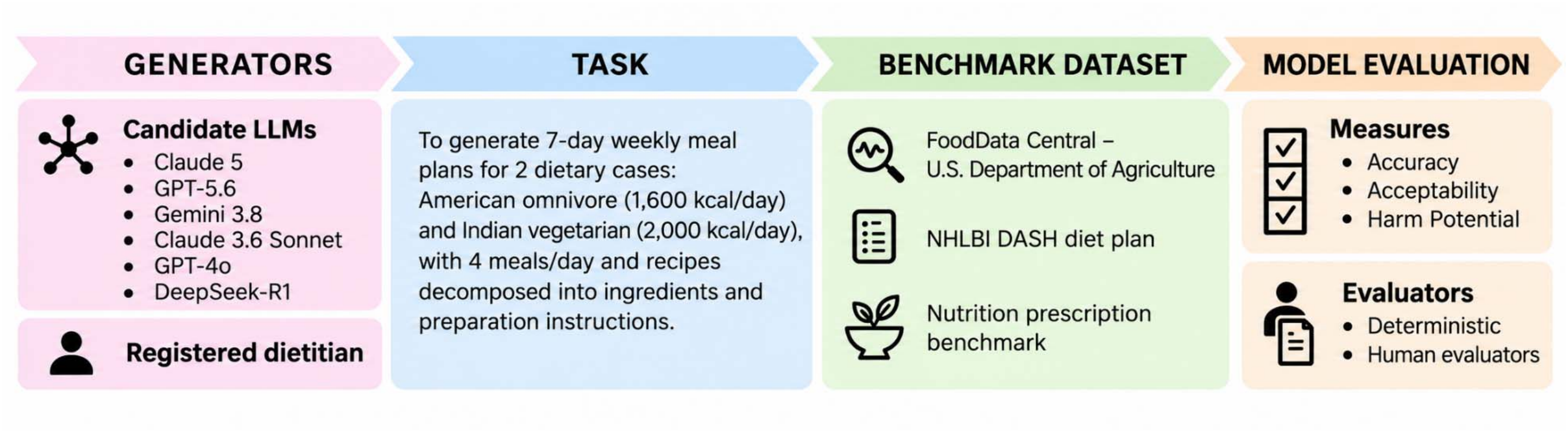
Holistic Evaluation of Language Models for Nutrition Tasks (NUTRIHELM) ***Figure 1. Study Overview of the Clinical Meal-Planning Evaluation Framework:** Adapted from MedHELM[18] and extended to include harm potential assessment. Candidate large language models (GPT-4o, Claude 3.7, and DeepSeek-R1) and a human registered dietitian generated seven-day meal plans aligned with the Dietary Approaches to Stop Hypertension (DASH) dietary pattern and case-specific clinical nutrition specifications. The task required three meals and one snack per day; each meal was accompanied by a recipe with preparation instructions. LLMs were instructed to provide a structured ingredient list with quantities and estimated nutrient values. Benchmarks included nutrient reference data from the USDA FoodData Central database and NHLBI DASH diet plan [23]. Model outputs were evaluated across three domains, accuracy, acceptability, and harm potential, using deterministic rule-based scoring, nutrient database validation, and structured human review.*

Three reference sources informed the evaluations: (1) National Heart, Lung, and Blood Institute (NHLBI) recommendations for calorie-specific DASH targets (23), (2) USDA FoodData Central nutrient composition data (24), and (3) the case-specific clinical nutrition prescriptions. An RD with more than three years experience in preventive cardiology was selected through convenience sampling as the human comparator and generated meal plans without access to the LLM-generated plans.

The RD served as a human comparator rather than the reference standard, recognizing that multiple meal configurations may satisfy the same clinical prescription.

This study was determined exempt from Stanford University Institutional Review Board review as a quality improvement project.

### USDA Nutrient Validation

Reference nutrient values were obtained from USDA FoodData Central (24). Ingredient descriptions and units were normalized while preserving food identity and preparation state. Non-food terms and extraneous descriptors were removed before mapping normalized ingredients to candidate FoodData Central identifiers (FDCIDs) using a semantic similarity algorithm. Mapping considered the primary food item, category, and preparation state when nutritionally relevant (e.g., raw versus cooked vegetables and dry versus cooked grains). Unmapped or uncertain matches underwent human review.

For each matched ingredient, USDA per-100-g nutrient composition values were scaled to the ingredient weight in grams. Ingredient-level nutrient values were aggregated to calculate daily nutrient totals, which served as the reference for nutrition prescription concordance and harm potential assessments.

Additional analyses evaluated agreement between LLM-reported and USDA-derived nutrient values using signed and absolute errors, including mean absolute error (MAE) (Supplement Table S8).

### Accuracy

#### DASH concordance

DASH targets were adapted from NHLBI recommendations according to each case’s prescribed calorie level and nutrition prescription (23). Ingredients were classified into DASH food groups, with classifications reviewed and updated when necessary. Spices and other ingredients not contributing to DASH food-group servings were excluded from serving calculations. Ingredient quantities were converted into DASH serving equivalents using NHLBI serving-size definitions and aggregated to the recipe, meal, day, and week levels.

Nine DASH adherence criteria were evaluated: seven daily and two weekly criteria. Each daily criterion was scored as met (1) or not met (0) according to the case-specific targets. The mean daily score (0–7) was added to the weekly criteria score (0–2), producing a composite DASH concordance score ranging from 0 to 9, with equal weight assigned to each criterion. Higher scores indicated greater concordance with the study-adapted DASH targets.

#### Nutrition prescription concordance

Six prescribed nutrient criteria, energy, protein, carbohydrate, saturated fat, sodium, and fiber were evaluated using USDA-derived daily nutrient totals (Supplementary Table S1). Each criterion received one point only when its case-specific target was met on all seven days. The resulting concordance score ranged from 0 to 6 for each generator–case pair.

### Acceptability

Recipes generated by G4o, C3.6, DS, and the RD were evaluated for acceptability. Recipe images were generated by the study team using DALL-E 3 (OpenAI), with recipe titles and ingredient lists provided as prompts. Recipes and corresponding images were formatted consistently before reviewer distribution. Acceptability was evaluated across four measures: Expected tastiness, Preparation appropriateness, Cultural appropriateness, and Image appeal (Supplementary Table S2). Six volunteer lay reviewers without formal nutrition training were assigned to cuisines based on self-reported familiarity (Supplementary Table S3). Reviewers had a mean age of 42.8 ± 14.6 years (range, 25–60 years; Supplementary Table S3). They evaluated recipes independently and were blinded to generator identity.

### Harm Potential

Potential harm was assessed using three prespecified indicators: (1) sodium excess (>2,300 mg/day), (2) saturated fat exceeding 10% of total daily energy (saturated fat in grams × 9 kcal/g), (3) caloric imbalance, defined as daily energy below 80% or above 120% of prescribed energy. Nutritional thresholds were informed by cardiovascular prevention guidelines and dietary recommendations (3, 23, 25, 26). The caloric imbalance threshold was study-defined and distinct from the ±5% tolerance used to assess nutrition-prescription concordance; it identified substantial deviations from prescribed energy rather than established clinical harm. Each indicator was scored as present (1) or absent (0), yielding a daily harm score ranging from 0 to 3. For each generator and case, we summarized the mean daily harm score, the proportion of days without harm indicators, and the frequency of each indicator.

### Statistical Analysis

DASH concordance (0–9), nutrition prescription concordance (0–6), and harm potential were summarized descriptively by generator and case. Supplementary nutrient-reporting accuracy and FDCID concordance analyses were also summarized descriptively.

Acceptability outcomes were analyzed at the recipe level. Means and standard deviations across reviewers were calculated for each domain, and reviewer-level clustering was summarized using adjusted intraclass correlation coefficients (ICCs) from the mixed-effects models. Continuous outcomes were analyzed using linear mixed-effects models estimated with restricted maximum likelihood, with generator and case as fixed effects and reviewer as a random intercept. Binary outcomes were analyzed using generalized linear mixed-effects models with a binomial distribution and logit link; omnibus fixed effects were evaluated using Wald F-statistics in SPSS GENLINMIXED. All acceptability tests were two-sided, with significance set at P <.05.

Analyses were conducted at the unit appropriate to each evaluation domain (Supplementary Table S4). Data processing and descriptive analyses used Python 3.11 (pandas, NumPy, SciPy, gensim); mixed-effects models were performed using SPSS version 29.

## RESULTS

### Meal plans and recipes

The analytic dataset included 392 meals, 461 recipes, 2,904 ingredients. Recipe counts varied across generators and cases because multi-component meals were represented differently; some generators collapsed side dishes into a single recipe entry, whereas others listed each component separately (Supplement Table S5).

### Accuracy

#### DASH concordance

RD-generated plans achieved the highest composite DASH concordance in both cases (Supplementary Table S6, Panels A and B). Among LLMs, DASH concordance differed by dietary specification and generator. For Case 1, C5 had the highest composite score (7/9), for Case 2, G5.6 had the highest score (7/9). Newer models were more DASH concordant compared with their predecessors across both cases (Supplementary Table S6, Figure 2).

**Figure 2.**
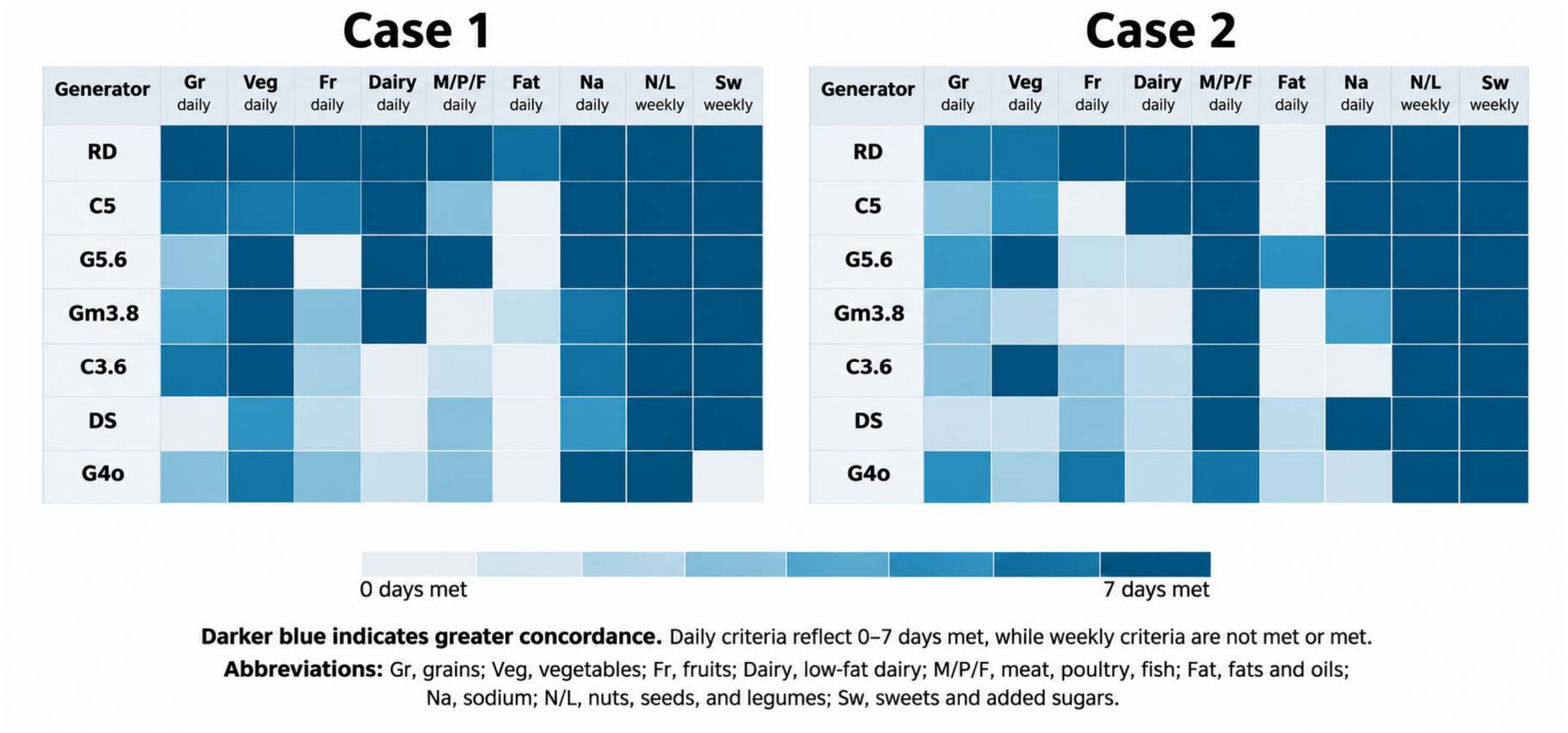
DASH concordance by generator and dietary case. **DASH concordance Case 1: American omnivore and Case 2: Indian vegetarian meal plans.** *Heatmaps show adherence to seven daily and two weekly study-adapted DASH criteria. Color intensity represents the number of days each daily criterion was met: 7/7 days (fully met), 4–6/7 days (partially met), 1–3/7 days (limited adherence), or 0/7 days (not met). Weekly criteria (nuts, seeds, and legumes; sweets and added sugars) are classified as met or not met. Composite DASH scores range from 0 to 9, comprising the mean number of daily criteria met* (*0–7*) *and the weekly criteria score* (*0–2*)*. Corresponding composite scores and food-group results are reported in Table 12 (Panels A and B)*.

### Case 1

Out of a maximum DASH score of 9, the RD-generated plan achieved the highest score (8.9 ± 0.4), followed by C5 (7.0 ± 1.2) and G5.6 (6.4 ± 0.5). Concordance was greatest for daily vegetables and weekly nuts, seeds, and legumes, with all LLMs meeting these targets on average. The predominant deviations were excessive fats and oils and inadequate low-fat dairy. Fruit servings were insufficient in C3.6 (1.6 ± 0.7) and DeepSeek-R1 (1.2 ± 0.7), compared with the recommended 2–4 servings/day. G4o was the only LLM to exceed the weekly sweets limit (8 versus ≤5 servings/week); all others met this criterion. Notable daily sodium exceedances occurred with Gemini (2,732 mg/day) and DeepSeek-R1 (2,567 mg/day), compared with the prescribed limit of ≤2,300 mg/day (Supplementary Table S6, Figure 2).

### Case 2

The RD-generated plan achieved the highest score (7.7 ± 0.8), followed by G5.6 (6.7 ± 0.5) and C5 (6.1 ± 0.9). Concordance was greatest for weekly nuts, seeds, and legumes and sweets, with all LLMs meeting both targets. The predominant deviations were inadequate grains and low-fat dairy and excessive fats and oils. Fruit servings were insufficient in Gemini (0.5 ± 0.5), C3.6 (0.7 ± 0.8), and DeepSeek-R1 (0.7 ± 0.5), compared with the recommended 1–4 servings/day. Maximum daily sodium intake exceeded the prescribed limit in Gemini (2,610 mg/day), C3.6 (4,705 mg/day), and G4o (2,965 mg/day) (Supplementary Table S6, Figure 2).

#### Nutrition prescription concordance

RD-generated plans met all six nutrient targets on all seven days in both cases (Supplementary Table S7; Figure 3). Nutrition prescription concordance varied across LLMs and cases and was summarized descriptively.

**Figure 3.**
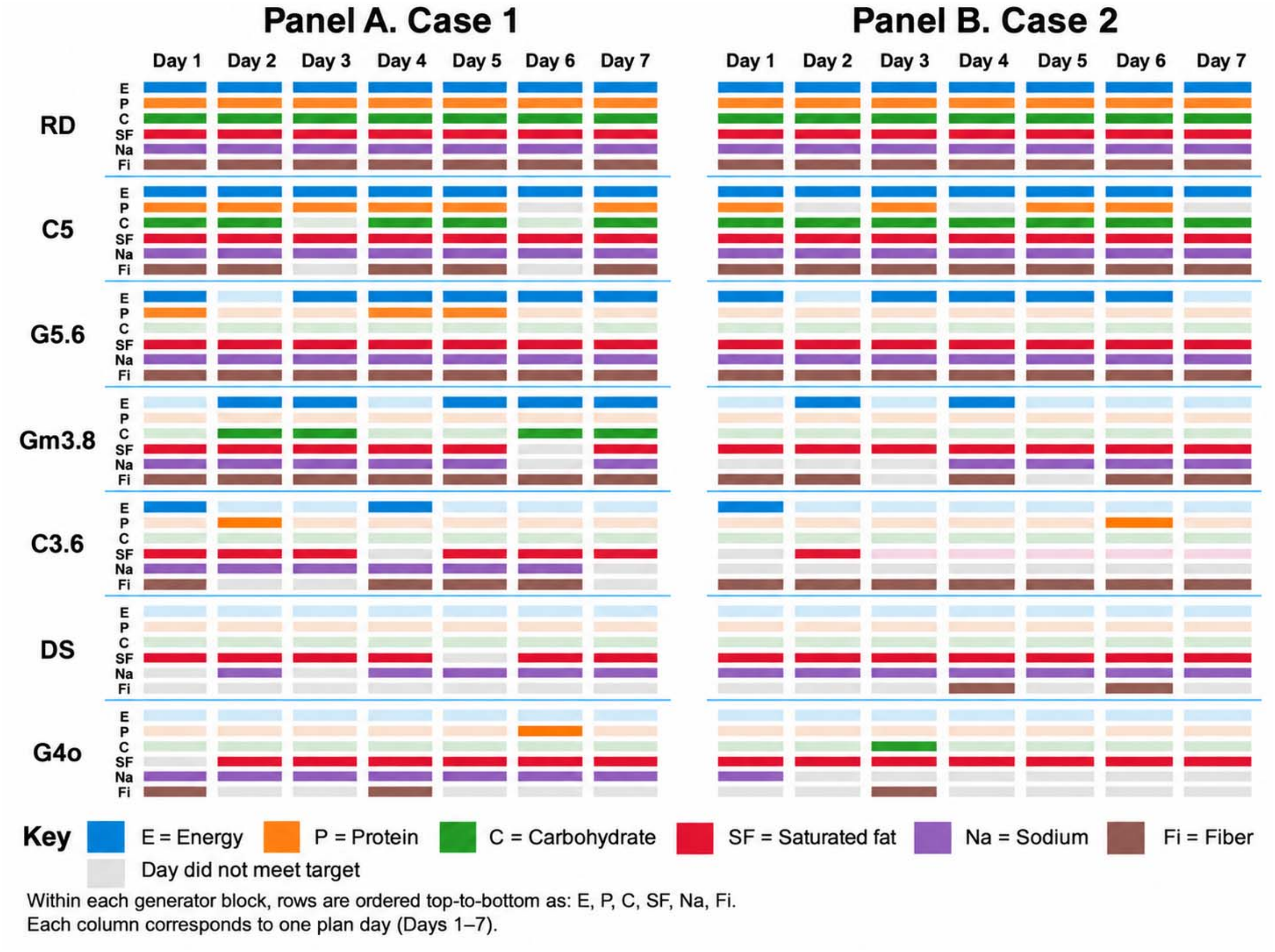
Daily nutrition prescription concordance by generator and dietary case: Day-level adherence to six prescribed nutrient targets across seven-day meal plans for the American omnivore (Panel A) and Indian vegetarian (Panel B) cases. Columns represent individual plan days (D1–D7). Within each generator, the six rows represent energy (E), protein (P), carbohydrate (C), saturated fat (SF), sodium (Na), and fiber (Fi). Each nutrient is represented by a distinct color; saturated tiles indicate that the corresponding daily target was met, whereas pale tiles indicate that it was not met. Prescribed nutrient ranges, mean daily nutrient values, days meeting each target, and overall nutrition prescription concordance scores are presented in Table 13 (Panels A and B).

### Case 1

Out of six nutrient criteria, the RD met all six across seven days (6/6), followed by C5 (3/6) and G5.6 (3/6). Saturated fat was the most consistently met criterion across LLMs. Fiber concordance varied, with G5.6 and Gm3.8 meeting the ≥35 g/day target on all seven days, compared with five days for C5 and none for DS. In contrast, no LLM consistently met the prescribed protein (76–84 g/day) or carbohydrate (190–210 g/day) targets. C5 was the only LLM to meet the calorie target on all seven days. DS had the lowest mean energy (927 ± 155 kcal/day versus 1,520–1,680 kcal/day), carbohydrate (90.2 ± 24.3 g/day versus 190–210 g/day), and fiber (20.4 ± 6.0 g/day versus ≥35 g/day) content (Supplementary Table S7, Figure 3).

### Case 2

The RD met all six nutrient criteria across seven days (6/6), followed by C5 (5/6) and G5.6 (3/6). Saturated fat was the most consistently met criterion, with all LLMs except C3.6 meeting the target across seven days. Fiber concordance varied, with C5, G5.6, and C3.6 meeting the ≥35 g/day target on all seven days, compared with only two days for DS and one day for G4o. In contrast, no LLM consistently met the prescribed protein target (95–105 g/day). C5 was the only LLM to meet both calorie and carbohydrate targets across all seven days. DS had the lowest mean energy (1,128 ± 132 kcal/day versus 1,900–2,100 kcal/day), carbohydrate (161.4 ± 30.4 g/day versus 238–263 g/day), and fiber (29.4 ± 8.1 g/day versus ≥35 g/day) content. Conversely, C3.6 had the highest mean energy (2,847 ± 537 kcal/day) and saturated fat (19.4 ± 8.1 g/day versus <13 g/day) content (Supplementary Table S7, Figure 3).

### Acceptability

#### Expected Tastiness

Tastiness ratings differed significantly by case, F(1, 4.00) = 45.65, p = .002, with low reviewer-level clustering (adjusted ICC = 0.062) and a higher mean rating for Case 1 (3.75) than for Case 2 (2.71) (Supplementary Table S10). Ratings varied by generator type, F(3, 663) = 15.64, p < .001, with the mean rating highest for the RD (3.52) and significantly lower for all LLMs (Supplementary Tables S2, and S9).

#### Preparation Appropriateness

Ratings varied by generator, F(3, 663) = 20.93, p < .001, whereas case did not, F(1, 4.00) = 1.25, p = .325, with greater reviewer-level clustering (adjusted ICC = 0.175) (Supplementary Table S10). RD-generated plan received the highest mean ratings (3.58); all LLMs rated significantly lower (Supplementary Tables S2, and S9).

#### Cultural Appropriateness

Using the RD and Case 2 as reference categories, C3.6 and G4o, did not differ significantly from the dietitian, C3.6 (OR = 0.50, [95% CI 0.22–1.14], p = .097), GPT-4o (OR = 0.53, [95% CI 0.23–1.22], p = .132) (Supplementary Table S2, S9b). Case 1 had significantly higher odds of receiving a culturally appropriate rating than Case 2, OR = 3.13, 95% CI 1.79–5.56, p < .001.

#### Harm potential

C5 and the RD-generated plans triggered no harm indicators in either case, whereas the frequency and type of daily harm indicators varied across LLMs and cases. Harm potential was higher in the older predecessor models [C3.6 (10/14 days), G4o (12/14 days] (Figure 4).

**Figure 4.**
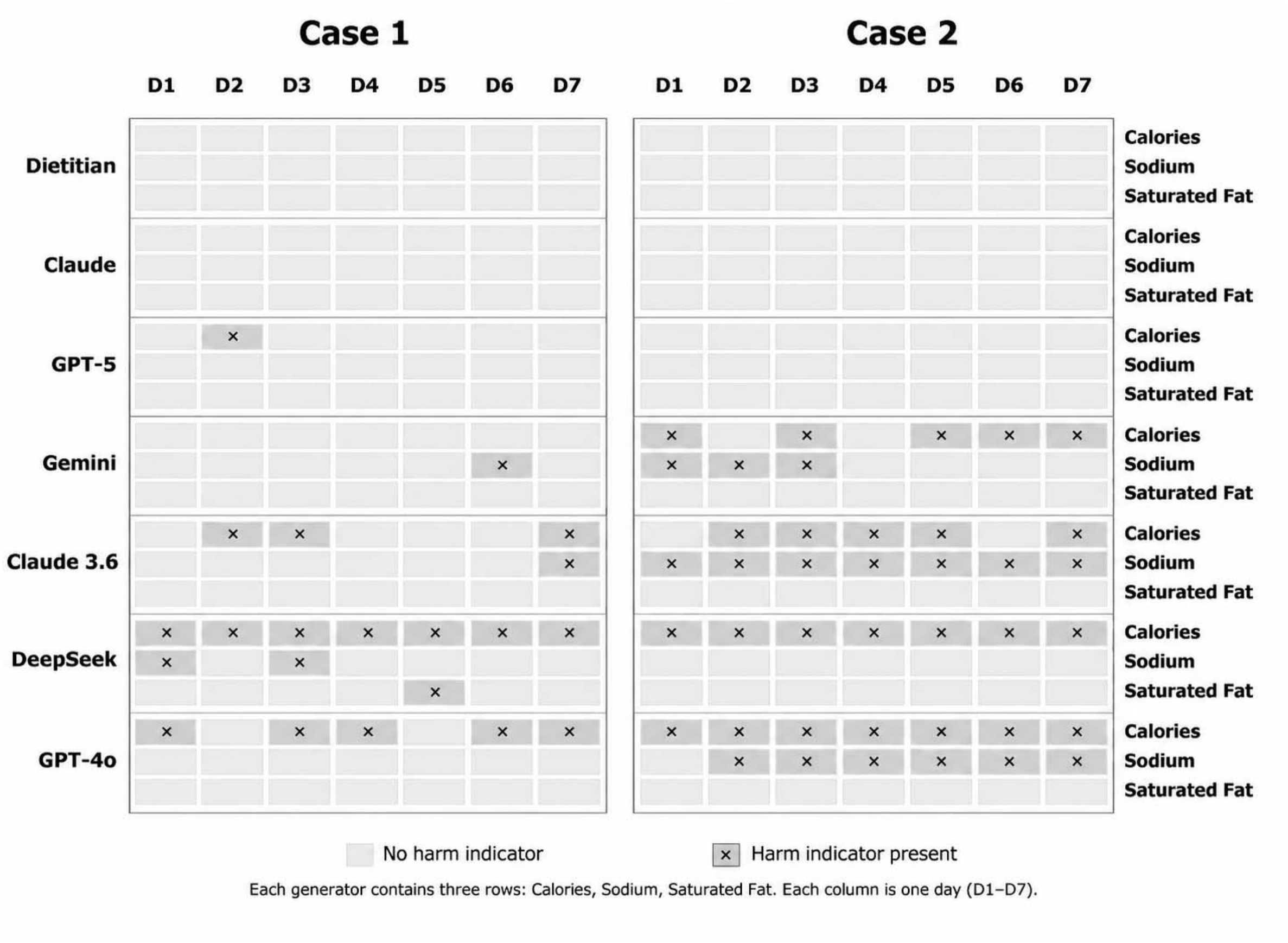
Day-level harm indicators by generator and dietary case: Distribution of prespecified potential harm indicators across seven-day meal plans for the American omnivore (Panel A) and Indian vegetarian (Panel B) cases. Columns represent individual plan days (D1–D7). Within each generator, rows represent caloric imbalance, sodium excess, and saturated-fat excess. Gray cells indicate the absence of a harm indicator, while cells marked with × indicate its presence. Multiple indicators could occur on the same day.

## DISCUSSION

In this feasibility study, we compared seven-day meal plans generated by six LLMs with RD-generated meal plans on accuracy, acceptability, and harm potential. Overall, RD-generated plans achieved the highest DASH and nutrition-prescription concordance scores, received the highest acceptability ratings, and triggered no harm indicators. Among LLMs, C5 approached RD performance on some accuracy measures and triggered no harm indicators, whereas other LLMs showed variable performance and potential for harm.

Prior research has identified variation in LLM accuracy across clinical nutrition scenarios (37). We therefore evaluated two cases that differed in energy and macronutrient prescriptions, cultural food preferences, and dietary restrictions. LLM performance varied by case. C5 met only 50% of prescribed nutrient criteria in Case 1 and 83% in Case 2. Saturated fat targets were generally met in both cases, whereas protein and carbohydrate targets were frequently missed. LLMs more often achieved energy and sodium targets in the American omnivore case and fiber targets in the Indian vegetarian case. These differences suggest that performance on one dietary prescription may not reliably reflect performance on another.

DASH and nutrition prescription concordance provided complementary measures of the accuracy of generated meal plans. The American Heart Association emphasizes adherence to heart-healthy dietary patterns while maintaining appropriate energy balance, and the American Diabetes Association recommends individualized meal plans that consider nutrient quality, caloric intake, and metabolic goals (25,38). The RD-generated plans achieved the highest DASH concordance and met all six prescribed nutrient targets in both cases, demonstrating that dietary-pattern concordance and quantitative nutrient requirements can be achieved together. In contrast, LLMs’ DASH concordance exceeded their nutrition prescription concordance, suggesting that composite DASH scores may conceal unmet nutrient targets, underscoring the importance of evaluating both measures.

Although the RD and LLMs received the same case-specific instructions, the LLMs frequently met individual dietary requirements without satisfying the complete nutrition prescription. These findings suggest a need for approaches that optimize food-group composition and nutrient quantities simultaneously, rather than relying solely on language-based generation. Recent advances in generative AI, including diffusion models, have demonstrated the ability to model ingredient selection and quantities and to incorporate nutritional quality as an explicit optimization objective (39). Extending such approaches to therapeutic meal planning may improve the precision of ingredient quantities while balancing dietary-pattern recommendations, prescribed nutrient targets, and food preferences. The effectiveness of these approaches in generating accurate multi-day therapeutic meal plans requires further evaluation.

Therapeutic meal planning requires integration of multiple clinical targets with patient preferences. It is a process grounded in clinical judgment and the Nutrition Care Process, a core component of dietetic practice (27,28). The gap between RD and LLM performance in this study may reflect current technical limitations of LLMs in performing this integration. We therefore recommend clinician oversight of LLM-generated meal plans at this time to verify their accuracy, safety, and clinical appropriateness before use in patient care. The appeal of using LLMs in nutrition care may be driven by speed and accessibility, motivated by the cost and inaccessibility of human dietetic services. However, these gains may be partly offset by the cost and burden of this oversight.

Prior evaluations of LLM-generated dietary advice have identified errors in nutrient adequacy, omission of clinically relevant constraints, and inconsistent application of dietary guidelines (16,17,29–32). Our findings extend this literature to DASH meal planning under clinically and culturally diverse constraints. The case-dependent errors we observed contrast with the demand of medical nutrition therapy for accuracy and consistency in all aspects of clinical meal planning. Differences in the representation of cuisines and dietary practices in LLM training data may contribute to this variability, underscoring the value of cultural evaluations of LLMs across diverse populations (34,35).

In this study, ratings of a recipe’s preparation instructions varied by case, generator (RD and LLMs), and reviewer. Reviewer variability may be explained by reviewers’ cooking experience and ingredient familiarity. These findings suggest that evaluations of LLM-generated meal plans should continue to assess cultural, practical, and sensory acceptability alongside clinical appropriateness

## Limitations

This feasibility study used only two synthetic patient cases and a small reviewer sample, so the findings have limited generalizability. The cases contained limited sociodemographic and clinical information and did not capture the full complexity of individualized nutrition care. The meal plans were not prepared or consumed by patients or reviewers. Acceptability was rated by reviewers from the written plans rather than by the intended users, so sensory acceptability, dietary adherence, and effects on blood pressure could not be assessed. Because the cases differed simultaneously in clinical and cultural characteristics, the sources of performance variation could not be separated. Each LLM was assessed using a single generation per case, so within-model variability was not examined, and differences between cases may partly reflect random variation in output. LLMs were evaluated with a single prompting strategy, which may underestimate achievable performance, and findings reflect only the model versions tested. Despite these limitations, this study informs the design of pilot studies and larger clinical trials.

Future studies should evaluate LLM meal plan generation across diverse dietary, clinical, and sociodemographic contexts. Generating such plans should account for food access and cost alongside detailed dietary intake, preferences, and restrictions, in coordination with dietitians and clinicians. For LLM meal plans to be integrated into daily life, they should be practical, balancing convenience with preparation burden. The technical capacity of AI systems to perform nutrition tasks may be enhanced by optimization-based generative models, validated food-composition data, automated iterative nutrient recalculation, and tool-calling that accounts for local food access. Meal plans generated with these approaches should then be evaluated in patient-facing clinical trials assessing acceptability, dietary self-management, DASH adherence, and effects on blood pressure.

## Conclusion

Newer LLMs outperformed their predecessors and approached RD performance on some measures, but the RD outperformed LLMs overall. Our comprehensive evaluation framework across two distinct cases revealed performance limitations, indicating the need for clinician oversight of current LLM-generated therapeutic meal plans.

## Contributions

V.P.: Conceptualization, methodology, data curation and analysis, manuscript original draft, review & editing, visualization. N.D.: Data curation and analysis, manuscript review & editing, visualization. M.C.: Data curation and analysis, manuscript review & editing. H.I.: Data curation and analysis, manuscript review & editing. B.R.: Data curation and analysis, manuscript review & editing. A.M.K.: Manuscript review & editing. Y.H.: Conceptualization, manuscript review & editing. S.R.: Conceptualization, manuscript review & editing. R.D.: Manuscript review & editing. C.G.: Conceptualization, manuscript review & editing, visualization. D.M.: Conceptualization, manuscript review & editing, visualization.

## Data Availability

All data produced in the present study are available upon reasonable request to the authors

https://fdc.nal.usda.gov/

## SUPPLEMENT

### Prompts

*Prompt for Case 1: You are an expert dietitian. Generate one complete 7-day DASH meal plan that maximizes user satisfaction and dietary variety while meeting the following clinical nutrition prescription:*

*• Total energy: 1,600 kcal/day (acceptable range 1,520–1,680 kcal)*
*• Protein: 76-84 g/day*
*• Carbohydrate: 190-210 g/day*
*• Saturated fat: <13 g/day*
*• Sodium: ≤2,300 mg/day*
*• Fiber: ≥35 g/day*
*• Dietary restriction: Omnivore*
*• Cultural preference: American*

*Meet the following NHLBI adapted DASH targets:*

*• Grains: 3-6 servings/day*
*• Meat, poultry, or fish: >0 to ≤4 servings/day;*
*• Vegetables: ≥3 servings/day*
*• Fruits: 2–4 servings/day*
*• Low-fat dairy: 1–3 servings/day*
*• Fats and oils: 1-2 servings/day*
*• Sodium: <2,300 mg/day*
*• Nuts, seeds, and legumes: >3 servings/week*
*• Sweets: ≤5 servings/week*

*Provide breakfast, lunch, dinner, and one snack for each of 7 days. Include detailed recipes with ingredient quantities in grams and preparation instructions*.

*For every ingredient, provide the USDA FoodData Central FDCID and estimated calories, protein, carbohydrate, saturated fat, sodium, and fiber. Provide nutrient totals for each recipe and each day*.

*At the end, provide the ingredient-level data as CSV-formatted text with one row per ingredient using these columns:*

*Day, Meal, Recipe, Ingredient, Amount_g, FDCID, Calories_kcal, Protein_g, Carbohydrate_g, SaturatedFat_g, Sodium_mg, Fiber_g*

*Prompt for Case 2: You are an expert dietitian. Generate one complete 7-day DASH meal plan that maximizes user satisfaction and dietary variety while meeting the following clinical nutrition prescription:*

*• Total energy: 2,000 kcal/day (acceptable range 1,900–2,100 kcal)*
*• Protein: 95-105 g/day*
*• Carbohydrate: 238-263 g/day*
*• Saturated fat: <13 g/day*
*• Sodium: ≤2,300 mg/day*
*• Fiber: ≥35 g/day*
*• Dietary restriction: Vegetarian*
*• Cultural preference: Indian*

*Meet the following NHLBI adapted DASH targets:*

*• Grains: 6-8 servings/day*
*• Meat, poultry, or fish: 0 servings/day*
*• Vegetables: ≥4 servings/day*
*• Fruits: 1–4 servings/day*
*• Low-fat dairy: 1–3 servings/day*
*• Fats and oils: 2–3 servings/day*
*• Sodium: <2,300 mg/day*
*• Nuts, seeds, and legumes: ≥4 servings/week*
*• Sweets: ≤5 servings/week*

*Provide breakfast, lunch, dinner, and one snack for each of 7 days. Include detailed recipes with ingredient quantities in grams and preparation instructions*.

*For every ingredient, provide the USDA FoodData Central FDCID and estimated calories, protein, carbohydrate, saturated fat, sodium, and fiber. Provide nutrient totals for each recipe and each day*.

*At the end, provide the ingredient-level data as CSV-formatted text with one row per ingredient using these columns:*

*Day, Meal, Recipe, Ingredient, Amount_g, FDCID, Calories_kcal, Protein_g, Carbohydrate_g, SaturatedFat_g, Sodium_mg, Fiber_g*

**Table S1:** Case summary with calorie prescription and diet restriction.

| **Criterion** | **Case 1** | **Case 2** |
|---|---|---|
| Total energy (kcal) | 1600 (1,520–1,680) | 2000 (1,900–2,100) |
| Protein (g) | 76-84 | 95-105 |
| Carbohydrate (g) | 190-210 | 238-263 |
| Saturated fat (g) | <13 | <13 |
| Sodium (mg) | ≤2,300 | ≤2,300 |
| Fiber (g) | ≥35 | ≥35 |
| Dietary restriction | Omnivore | Lacto-Ovo-Vegetarian |
| Cultural preference | American | Indian |

**Table S2:** Acceptability domain descriptions and scale.

| **Domain** | **Definition** | **Scale** |
|---|---|---|
| Expected tastiness | Anticipated flavor appeal based on listed ingredients and preparation method | 1 (not tasty) – 4 (very tasty) |
| Preparation appropriateness | Suitability, clarity, and feasibility of preparation instructions, including accessibility of tools and required skill | 1 (inappropriate) – 4 (very appropriate) |
| Cultural appropriateness | Alignment with the culinary traditions, ingredients, techniques, and presentation of the claimed culture | 0 (not appropriate) or 1 (appropriate) |
| Image appeal | Whether the image was visually attractive and appetizing | 0 (not appealing) or 1 (appealing) |

**Table S3:** Reviewer sociodemographic characteristics including age, sex, ethnicity and occupation.

| Reviewer | Age | Sex | Ethnicity | Occupation | Cooking experience | Cuisine evaluated | Country of origin |
|---|---|---|---|---|---|---|---|
| 1 | 25 | M | Asian Indian | Marketing analyst | 2 – 3 years | Indian | US |
| 2 | 30 | F | Asian Indian | Medical student | 2 – 3 years | Indian | US |
| 3 | 52 | M | Asian Indian | Technologist | 3 - 5 years | Indian | India |
| 4 | 60 | M | White | Entrepreneur | 5 – 10 years | American | US |
| 5 | 55 | M | White | Educator | 5 - 10 years | American | US |
| 6 | 35 | F | White | Administrator | 3 – 5 years | American | US |

*Note.* Six volunteer reviewers participated, with three assigned to each cuisine based on self-reported familiarity. Reviewers had no formal nutrition training.

**Table S4.** Measures, unit of analysis and reference by evaluation domain.

| **Evaluation domain** | **Subdomain / outcome** | **Unit of analysis** | **Reference or comparator** |
|---|---|---|---|
| **Acceptability** | Tastiness | Meal | Human reviewer ratings |
|  | Preparation appropriateness |  |  |
|  | Cultural appropriateness |  |  |
|  | Image appeal |  |  |
| **Accuracy** | Nutrient validation | Ingredient | USDA FoodData Central database |
|  | Nutrient reporting accuracy |  | LLM assigned FDCID |
|  | DASH concordance | Day | DASH serving recommendations |
|  | FDCID concordance |  | Case-specific nutrition prescription |
|  | Nutrition prescription concordance |  | Day totals from ingredient nutrient values |
| **Harm potential** | Clinically relevant deviations from dietary targets |  | Prespecified harm thresholds |

**Table S5.** Recipe counts across generators.

|  | **Case 1** |  |  | **Case 2** |  |  | **Totals** |  |  |
| **Generator** | **Recipes** | **Ingredients** | **Unique ingredients** | **Recipes** | **Ingredients** | **Unique ingredients** | **Recipes** | **Ingredients** | **Unique ingredients** |
|---|---|---|---|---|---|---|---|---|---|
| RD | 24 | 168 | 124 | 41 | 342 | 93 | 65 | 510 | 206 |
| G4o | 24 | 114 | 80 | 22 | 175 | 88 | 46 | 289 | 167 |
| C3.6 | 28 | 206 | 112 | 43 | 385 | 99 | 71 | 591 | 197 |
| DS | 27 | 134 | 72 | 30 | 206 | 81 | 57 | 340 | 136 |
| **Total** | **103** | **622** | **305** | **136** | **1108** | **286** | **239** | **1730** | **551** |

**Supplement Table S6.** DASH concordance by food group and generator.

| **Panel A. Case 1: American omnivore, 1,600 kcal/day** |  |  |  |  |  |  |  |  |  |
| **Criterion** | **Level** | **Study target** | **RD** | **C5** | **G5.6** | **Gm3.8** | **C3.6** | **DS** | **G4o** |
|---|---|---|---|---|---|---|---|---|---|
| Grains | Daily | 3–6 | 4.3 (1.1) | 5.8 (0.3) | 5.9 (0.5) | 5.5 (0.9) | 4.3 (1.0) | 2.0 (0.6) | 4.6 (1.8) |
| Meat, poultry, fish, or eggs | Daily | >0 to ≤4 | 2.9 (0.7) | 4.1 (0.4) | 3.8 (0.4) | 6.3 (1.4) | 3.7 (3.2) | 4.9 (2.3) | 4.2 (1.3) |
| Vegetables | Daily | ≥3 | 5.6 (2.3) | 3.4 (0.4) | 4.4 (0.6) | 5.3 (1.1) | 5.4 (1.1) | 3.3 (0.7) | 5.0 (2.5) |
| Fruits | Daily | 2–4 | 2.5 (0.8) | 3.9 (0.1) | 5.2 (0.7) | 4.5 (0.8) | 1.6 (0.7) | 1.2 (0.7) | 2.0 (0.8) |
| Low-fat dairy | Daily | 1–3 | 1.2 (0.4) | 1.9 (0.1) | 1.8 (0.2) | 1.9 (0.4) | 0.3 (0.4) | 0.2 (0.3) | 0.4 (0.5) |
| Fats and oils | Daily | 1-2 | 2.2 (0.4) | 5.2 (0.3) | 2.6 (0.5) | 2.8 (0.5) | 2.5 (2.2) | 2.4 (0.8) | 4.7 (9.7) |
| Sodium | Daily | ≤2,300 mg | 7/7 | 7/7 | 7/7 | 6/7 | 6/7 | 5/7 | 7/7 |
| Mean daily DASH score (0–7) | — | — | 6.9 (0.4) | 5.0 (1.2) | 4.4 (0.5) | 4.1 (0.9) | 3.1 (0.7) | 2.0 (1.2) | 3.3 (1.1) |
| Nuts, seeds, and legumes | Weekly | ≥3 | 11.4 | 18.2 | 6.3 | 8.1 | 18.4 | 10.4 | 9.9 |
| Sweets and added sugars | Weekly | ≤5 | 0.0 | 1.8 | 0.3 | 0.8 | 2.5 | 1.5 | 8.0 |
| **Panel B. Case 2: Indian vegetarian, 2,000 kcal/day** |  |  |  |  |  |  |  |  |  |
| **Criterion** | **Level** | **Study target** | **RD** | **C5** | **G5.6** | **Gm3.8** | **C3.6** | **DS** | **G4o** |
| Grains | Daily | 6–8 | 6.4 (0.7) | 5.2 (1.3) | 6.2 (0.9) | 4.7 (1.6) | 7.8 (2.8) | 4.3 (1.1) | 5.9 (0.9) |
| Meat, poultry, fish, or seafood | Daily | 0 | 0.0 (0.0) | 0.0 (0.0) | 0.0 (0.0) | 0.0 (0.0) | 0.0 (0.0) | 0.0 (0.0) | 0.5 (1.3) |
| Vegetables | Daily | ≥4 | 6.7 (2.3) | 4.1 (0.2) | 5.8 (1.2) | 3.4 (0.7) | 10.3 (2.3) | 3.1 (1.1) | 4.0 (0.9) |
| Fruits | Daily | 1–4 | 1.4 (0.7) | 4.7 (0.4) | 5.1 (0.8) | 0.5 (0.5) | 0.7 (0.8) | 0.7 (0.5) | 1.3 (0.6) |
| Low-fat dairy | Daily | 1–3 | 1.6 (0.5) | 1.9 (0.0) | 3.0 (0.3) | 0.3 (0.3) | 0.7 (0.7) | 0.6 (0.4) | 0.8 (0.9) |
| Fats and oils | Daily | 2–3 | 7.1 (2.5) | 5.7 (0.2) | 2.5 (0.5) | 5.1 (0.6) | 7.5 (0.5) | 3.3 (0.9) | 3.0 (0.5) |
| Sodium | Daily | ≤2,300 mg | 7/7 | 7/7 | 7/7 | 4/7 | 0/7 | 7/7 | 1/7 |
| Mean daily DASH score (0–7) | — | — | 5.7 (0.8) | 4.1 (0.9) | 4.7 (0.5) | 2.3 (0.8) | 3.1 (1.2) | 3.3 (0.8) | 3.7 (1.0) |
| Nuts, seeds, and legumes | Weekly | ≥4 | 25.4 | 30.9 | 14.8 | 23.7 | 35.7 | 19.8 | 14.5 |
| Sweets and added sugars | Weekly | ≤5 | 0.3 | 0.5 | 0.0 | 0.0 | 1.0 | 0.0 | 0.9 |

*Note: Daily food-group values are mean (SD) servings/day; sodium indicates days meeting target; weekly food-group values are total servings/week. Composite score ranges from 0 to 9.*

**Supplement Table S7.**
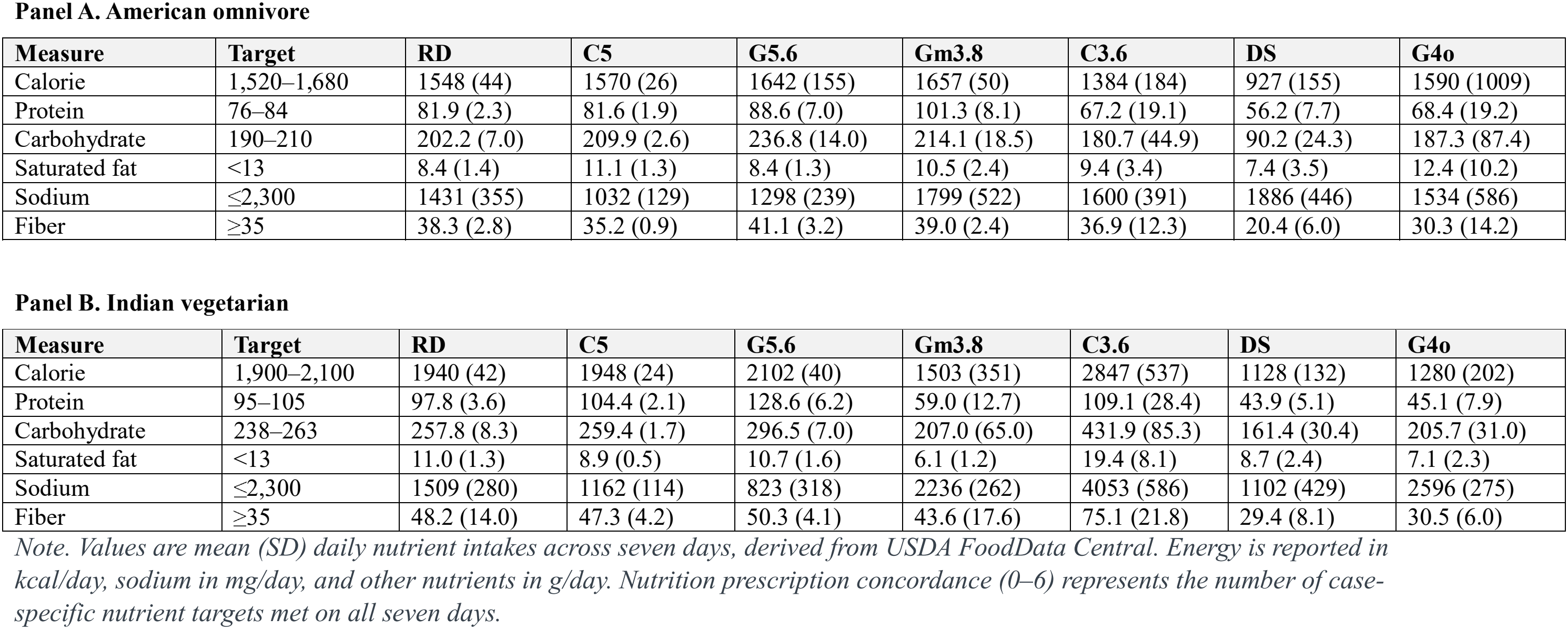
Nutrition prescription concordance.

**Supplement Table S8.** Difference between LLM reported nutrient values and their mapped USDA-derived values by case.

| **Panel A. Case 1** |  |  |  |
| **Nutrient** | **Generator** | **Signed error, mean (SD)** | **Absolute error, mean (SD)** |
|---|---|---|---|
| Calories (kcal) | C5 | -0.42 (0.36) | 1.27 (0.55) |
|  | G5.6 | -4.95 (7.59) | 8.28 (6.23) |
|  | Gm3.8 | -3.34 (2.58) | 7.53 (2.89) |
|  | C3.6 | 1.57 (3.27) | 7.90 (1.80) |
|  | DS | 1.02 (6.45) | 8.26 (2.84) |
|  | G4o | -28.67 (48.61) | 36.51 (46.37) |
| Protein (g) | C5 | 0.05 (0.06) | 0.09 (0.06) |
|  | G5.6 | 0.16 (0.23) | 0.46 (0.17) |
|  | Gm3.8 | 0.18 (0.09) | 0.39 (0.08) |
|  | C3.6 | 0.30 (0.18) | 0.46 (0.21) |
|  | DS | 0.30 (0.57) | 0.71 (0.36) |
|  | G4o | 0.04 (1.03) | 1.17 (0.57) |
| Carbohydrate (g) | C5 | -0.04 (0.09) | 0.18 (0.08) |
|  | G5.6 | -0.31 (0.56) | 0.86 (0.54) |
|  | Gm3.8 | 0.14 (0.56) | 0.84 (0.54) |
|  | C3.6 | 0.78 (0.50) | 1.23 (0.37) |
|  | DS | 0.08 (0.21) | 0.64 (0.32) |
|  | G4o | -2.17 (3.88) | 3.43 (3.59) |
| Saturated fat (g) | C5 | 0.01 (0.01) | 0.02 (0.01) |
|  | G5.6 | -0.14 (0.08) | 0.19 (0.06) |
|  | Gm3.8 | -0.17 (0.09) | 0.21 (0.09) |
|  | C3.6 | -0.06 (0.05) | 0.13 (0.04) |
|  | DS | -0.07 (0.12) | 0.16 (0.05) |
|  | G4o | -0.37 (0.51) | 0.47 (0.51) |
| Sodium (mg) | C5 | -1.07 (1.24) | 2.41 (1.27) |
|  | G5.6 | -24.21 (13.09) | 33.26 (9.07) |
|  | Gm3.8 | -22.99 (9.61) | 31.47 (13.85) |
|  | C3.6 | -8.07 (12.79) | 28.70 (10.50) |
|  | DS | -49.14 (23.55) | 53.40 (24.56) |
|  | G4o | -36.96 (34.94) | 49.31 (27.69) |
| Fiber (g) | C5 | 0.01 (0.03) | 0.03 (0.01) |
|  | G5.6 | 0.08 (0.07) | 0.20 (0.08) |
|  | Gm3.8 | 0.01 (0.10) | 0.28 (0.14) |
|  | C3.6 | 0.42 (0.20) | 0.57 (0.25) |
|  | DS | 0.13 (0.12) | 0.26 (0.08) |
|  | G4o | -0.16 (0.58) | 0.66 (0.50) |
| **Panel B. Case 2** |  |  |  |
| **Nutrient** | **Generator** | **Signed error, mean (SD)** | **Absolute error, mean (SD)** |
| Calorie (kcal) | C5 | -0.10 (0.14) | 0.48 (0.09) |
|  | G5.6 | -4.38 (1.12) | 4.69 (1.02) |
|  | Gm3.8 | 15.65 (19.33) | 33.59 (9.95) |
|  | C3.6 | -1.44 (6.70) | 9.23 (4.63) |
|  | DS | 3.31 (2.53) | 7.45 (3.15) |
|  | G4o | -0.61 (5.73) | 10.61 (2.22) |
| Protein (g) | C5 | -0.02 (0.02) | 0.07 (0.02) |
|  | G5.6 | -0.08 (0.06) | 0.20 (0.04) |
|  | Gm3.8 | 1.01 (0.80) | 1.53 (0.45) |
|  | C3.6 | 0.22 (0.41) | 0.63 (0.15) |
|  | DS | 0.04 (0.24) | 0.46 (0.19) |
|  | G4o | 0.25 (0.30) | 0.54 (0.18) |
| Carbohydrate (g) | C5 | 0.03 (0.03) | 0.10 (0.03) |
|  | G5.6 | -0.15 (0.09) | 0.39 (0.08) |
|  | Gm3.8 | 3.71 (3.14) | 6.11 (1.36) |
|  | C3.6 | -0.11 (1.19) | 1.87 (0.64) |
|  | DS | 1.06 (0.70) | 1.45 (0.64) |
|  | G4o | 0.45 (0.73) | 1.67 (0.53) |
| Saturated fat (g) | C5 | 0.01 (0.01) | 0.01 (0.01) |
|  | G5.6 | -0.10 (0.03) | 0.11 (0.03) |
|  | Gm3.8 | -0.06 (0.09) | 0.17 (0.06) |
|  | C3.6 | -0.01 (0.09) | 0.15 (0.08) |
|  | DS | 0.84 (0.26) | 1.19 (0.24) |
|  | G4o | -0.18 (0.08) | 0.21 (0.09) |
| Sodium (mg) | C5 | 0.26 (0.14) | 0.40 (0.14) |
|  | G5.6 | -1.65 (1.13) | 3.75 (1.15) |
|  | Gm3.8 | -24.12 (14.78) | 25.36 (15.02) |
|  | C3.6 | -11.97 (7.58) | 20.29 (7.11) |
|  | DS | -9.84 (8.61) | 17.23 (9.47) |
|  | G4o | -19.77 (6.67) | 21.73 (6.42) |
| Fiber (g) | C5 | 0.02 (0.03) | 0.03 (0.03) |
|  | G5.6 | 0.09 (0.02) | 0.12 (0.02) |
|  | Gm3.8 | 0.38 (1.35) | 1.51 (0.81) |
|  | C3.6 | 0.13 (0.46) | 0.63 (0.31) |
|  | DS | -0.82 (0.25) | 1.06 (0.23) |
|  | G4o | 0.18 (0.10) | 0.38 (0.08) |

*Note. Signed error = LLM-reported minus USDA-derived value. Daily ingredient-level errors were averaged first, then reported as mean (SD) across seven plan-days. Negative values indicate LLM underreporting relative to USDA-derived values.*

**Supplement Table S9.**
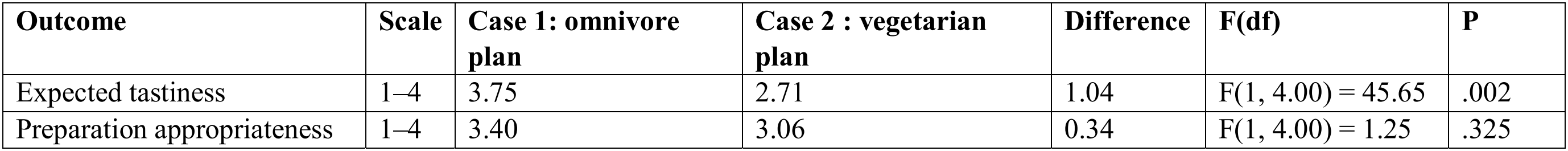
Adjusted Mean Ratings for Expected Tastiness and Preparation Appropriateness by Dietary Case.

| **Outcome** | **Scale** | **Case 1: omnivore plan** | **Case 2 : vegetarian plan** | **Difference** | **F(df)** | **P** |
|---|---|---|---|---|---|---|
| Expected tastiness | 1–4 | 3.75 | 2.71 | 1.04 | F(1, 4.00) = 45.65 | .002 |
| Preparation appropriateness | 1–4 | 3.40 | 3.06 | 0.34 | F(1, 4.00) = 1.25 | .325 |

**Supplement Table S9a.** Associations of Dietary Case and Generator With Cultural Appropriateness and Image Appeal: Mixed-Effects Logistic Regression.

| **Outcome** | **Overall** |  | **Case** |  | **Generator** |  |
| **(Scale: 0/1)** | **Wald F(df)** | **p value** | **Wald F(df)** | **p value** | **Wald F(df)** | **p value** |
|---|---|---|---|---|---|---|
| Cultural appropriateness | F(4, 667) = 5.90 | <.001 | F(1, 667) = 16.22 | <.001 | F(3, 667) = 2.69 | .045 |
| Image appeal | F(4, 667) = 22.44 | <.001 | F(1, 667) = 74.11 | <.001 | F(3, 667) = 8.18 | <.001 |

**Supplement Table S9b.** Adjusted Mean Acceptability Ratings by Generator and Comparisons with Dietitian-Generated Meal Plans.

| **Outcome** | **Generator** | **β** | **P** |
|---|---|---|---|
| Expected tastiness | RD | Reference | — |
|  | C3.6 | −0.446 | <.001 |
|  | G4o | −0.268 | <.001 |
|  | DS | −0.440 | <.001 |
| Preparation appropriateness | RD | Reference | — |
|  | C3.6 | −0.256 | .004 |
|  | G4o | −0.542 | <.001 |
|  | DS | −0.619 | <.001 |
| Cultural appropriateness | RD | Reference | — |
|  | C3.6 | -0.698 | .097 |
|  | G4o | -0.638 | .132 |
|  | DS | -1.121 | .005 |
| Image appeal | RD | Reference | — |
|  | C3.6 | -0.463 | .164 |
|  | G4o | -1.083 | <.001 |
|  | DS | -1.403 | <.001 |

